# A Multi-Cohort Modeling Framework for Parkinson’s Disease Motor Progression Using Hoehn & Yahr Staging

**DOI:** 10.64898/2026.12.06.26369716

**Authors:** Lietsel Jones, Nicole Kuznetsov, Katerina Markopolou, Bruce Chase, Lara M. Lange, Lasse Pihlstrøm, Haugesag Lie, Raquel Real, Emily Navarro-Jones, Roger Albin, Prabesh Kanel, Alberto J. Espay, Luca Marsili, Iro Boura, Cleanthe Spanaki, Maria Stamelou, Kathrin Brockmann, Thomas Gasser, Claudia Schulte, Rejko Kruger, Jean-Christophe Corvol, Alexis Brice, Emna Bouhajja, Özgür Öztop Çakmak, Sibel Ertan, Sergiu Groppa, Nils Schröter, Nathaly O. Chinchihualpa Paredes, David G. Standaert, Talene Yacoubian, Lauren Ruffrage, Alexander Balck, Christine Klein, Norbert Brüggemann, Pablo Mir, Miguel Martin Bornez, Toni Pitcher, Tim Anderson, Daniel Myall, Chin-Hsien Lin, Njideka Okubadejo, Oluwadamilola Ojo, Ignacio Mata, Lucilla Parnetti, Joshua M. Shulman, Cyrus Zabetian, Marie Vidailhet, David Hafler, Alberto Imarisio, Enza Maria Valente, Micol Avenali, Lana Chahine, Oury Monchi, Edward A. Fon, Thashi Chang, Cornelis Blauwendraat, Laurel A. Screven, Huw Morris, Hirotaka Iwaki, the Global Parkinson’s Genetics Program

## Abstract

**Objective:** Using the Hoehn & Yahr (HY) staging scale, we sought to evaluate the longitudinal trajectory of HY staging following motor symptom onset and diagnosis and identify critical variables for robust analysis of clinical disease progression. The broader aim of this exploratory analysis is to identify reproducible approaches for motor progression modeling and provide insight into patient stratification that can facilitate participation in clinical trials.

**Background:** Motor progression in Parkinson’s disease is heterogeneous, and factors influencing patient trajectories are not well characterized. Reaching HY Stage 3 (HY3) is a time-sensitive marker for PD functional status, thus making it a useful clinical outcome to monitor progression. A reproducible modeling framework for motor progression utilizing HY3 as an endpoint has not yet been established.

**Methods:** 38 cohorts with a total of 14,250 individuals with Hoehn & Yahr scores and clinical data in GP2 Release 12 were available for assessment. We validated HY3 as a clinically meaningful outcome in our models, and assessed its robustness against medication effects by measuring time-to-HY3 differences between medication ON and OFF states in PPMI data. To assess whether critical variables such as age, sex, and disease duration are associated with a higher probability of a HY3 outcome, we performed logistic regression on cross-sectional data. Cox proportional hazard models were used to determine which of these variables influence disease progression. A total of 31 cohorts, 13,727 individuals were analyzed in the cross-sectional model while 16 cohorts with 6,936 were analyzed in the longitudinal model. Final models were selected via a multivariate meta-analysis, excluding non-significant terms.

**Results:** There was no significant difference in time-to-HY3 between ON and OFF states suggesting that medication status has a limited impact on the HY3 outcome in early disease. In the logistic regression analysis, age, sex, and disease duration were significant with low heterogeneity. The squared terms for age and disease duration were also significant indicating a non-linear pattern at baseline. In Cox proportional hazard models, age and disease duration at baseline were significantly associated with time to HY3, but the effect of age showed heterogeneity across cohorts (I² = 88.8%), and was therefore not suitable for pooled cross-cohort analyses.

**Conclusion:** We found that for a baseline severity analysis, HY3 could be analyzed by a model with age, sex and disease duration plus squared terms of age and disease duration in a pooled single-model analysis. In contrast, for longitudinal analysis, the base model of age, sex and disease duration without a higher order term is sufficient, but should be analyzed at a cohort-level. The analytical framework established by this study using a relatively stable clinical outcome such as HY3 is designed to be transferable to multi-ancestry, multi-cohort consortia to enable reliable motor progression modeling for downstream genetic analyses.

## INTRODUCTION

Parkinson’s disease (PD) is a common neurodegenerative disorder. Currently, disease onset is defined by the appearance of motor symptoms. However, non-motor symptoms often precede motor symptom onset. Once motor symptoms emerge, the disease progresses with increasing motor disability, development of motor complications, autonomic symptom burden, and cognitive dysfunction^1^. From a clinical perspective, PD motor progression is heterogeneous and patients differ in the rates at which they reach disability milestones. As the underlying molecular mechanisms are not known, there is a need to understand disease biology. One possible explanation is that genetic factors not only influence disease risk, but also disease progression. One approach to exploring these underlying mechanisms is to study the genetic determinants of progression with genome-wide association studies (GWAS) as used to study disease risk. Given the phenotypic heterogeneity of PD it is necessary to combine multiple cohorts to conduct a large-scale study.

While a reliable biomarker for monitoring disease progression has not been established in PD, disease staging systems such as the widely used Hoehn and Yahr stage have been validated as measures of motor disease progression. The Hoehn and Yahr staging system (HY) was described in 1967 by Margaret Hoehn and Melvin Yahr and defines PD disease stages from unilateral to bilateral disease, increasing severity of the motor deficit, followed by worsening impairment of gait and balance^2^. It can be easily performed during routine clinical assessments and has been widely used as an indicator of disease progression and severity^2^. A HY score of 3 (HY3) or higher is characterized by moderate bradykinesia and impaired postural reflexes on the retropulsion test, which can be assessed with high inter-rater reliability. HY3 represents a clinically meaningful milestone that has been validated as a significant transition to a more advanced stage of motor disease [ 2]. This transition has been previously validated in longitudinal studies as a clinically meaningful milestone for monitoring motor progression^2^, and in assessing the role of genetic risk in disease progression in multi-cohort settings^4,5^.

However, the validity and stability of HY3 as outcome under medication, the method of building the appropriate model to maximize power of the study, and the metrics to decide whether to deploy a single analysis of a pooled dataset as opposed to a meta-analysis of cohort-level analysis have not been deeply explored. The objectives of this study are to validate HY≥3 as a robust outcome across medication states and propose a reusable framework for HY3 analysis. We implemented a two-stage model building process to establish cross-sectional and progression models that included key variables such as age, sex, and disease duration (most commonly available across studies) and possible non-linear associations and interactive relationships, and developed rules for assessing heterogeneity and cohort pooling. Finally, our stepwise approach tested covariate associations in a large-scale, multi-ancestry context to guide future genetic analyses in order to understand clinical progression further.

## METHODS

### Cohorts and Data Quality

The Global Parkinson’s Genetics Program (GP2) is a global and multi-cohort initiative with regular data releases. In Release 12 (July 2026) clinical data, 38 available studies initially included 14,250 individuals with PD and 39,831 clinical observations. For model stability, data quality control filters were applied: filters reduced disease duration to ≤ 20 years since approximately 95% of observations fell within this range, and extreme disease duration could skew the results. In addition, cases that reached HY4+ within one year of disease duration were excluded. The resulting analytical dataset consisted of 31 studies, 2 of which were of non-European ancestry (African/African Admixed and East Asian), 13,727 individuals, and 37,466 observations (Figure S1).

### Harmonization and Outcome Definition

To ensure consistency across cohorts and account for low sample sizes in modified stages, the modified HY stages were collapsed into integer values as defined in the original version of the staging system. Time to a HY stage of 3 or greater was defined as the outcome of interest, with the time-scale represented as months since the baseline assessment.

Age at baseline, sex, and disease duration were selected as the base covariates. Depending on data coverage per cohort, disease duration was either calculated from disease onset or diagnosis (Table 1). To reduce the chance of multicollinearity for non-linear and interaction terms, age and disease duration were each centered around their pooled grand mean across eligible cohorts per model type.

### Outcome Robustness

The Parkinson’s Precision Medicine Initiative (PPMI) is a large de novo cohort. When patients start PD medication, they are assessed without taking medication the day of their clinic visit. This OFF state assessment is followed by taking medication and being evaluated in an ON state. ON and OFF state motor scores are recorded to evaluate motor status with and without medication. We used PPMI as a validation cohort and considered scores recorded during the pre-medication-initiation/ON state and pre-medication-initiation/OFF states to test the impact of ON/OFF status on time-to-HY3. Some individuals had unknown clinical states during assessments which were dropped after the initiation of the PD medication. To evaluate the robustness of this outcome, a time-to-HY3 stratified by ON/OFF state was performed on a validation dataset from PPMI with 722 individuals and 2,769 observations (Figure S3).

### Model Building

The model building pipeline implemented cross-sectional modeling using logistic regression (LR) to determine the likelihood of a patient being HY3+ at baseline, and using Cox proportional hazards (CPH) to estimate time-to-event (HY3+). First, a base model was fit using logistic regression and Cox proportional hazards to determine the association between key variables -age (linear), sex (binary), and disease duration (linear) with the HY3 outcome. This was done on a per-cohort level, then meta-analyzed using a random effect model. Heterogeneity was summarized per term using I², Cochran’s Q, and p(Q).

To decide which additional covariates should be included alongside the base model formula, candidate terms were sequentially tested against each model type. Candidate terms included higher-order terms for age and disease duration (squared and then cubed) to account for potential non-linear relationships^6^, and sex interaction effects between age and disease duration. Applying a stepwise approach, each term was tested in the same manner of the base model. Terms were retained in the final models only if they reached statistical significance (p < 0.05) in the meta-analysis.

Study-level modeling followed by meta-analysis can account for cross-cohort differences. To determine the suitability of pooling cohorts a two-step gated decision tree was used. Following the meta-analysis, a one-stage pool analysis was conducted by pooling individual-level data across cohorts and fitting each final model with cohort as a covariate. Estimates were compared to the meta-analysis results to assess whether pooling is an appropriate approach per model type. If the pooled estimates fell within the 95% confidence interval (CI) of the meta-analysis estimate and agreed on significance (both significant or both non-significant), then cohorts are eligible for pooling, following qualitative assessment of heterogeneity. If I^2^ indicates low heterogeneity then pooled analysis would be appropriate. However, if heterogeneity is high according to Higgin’s conventional benchmark for considerable heterogeneity (I^2^ > 75%)^7^, per-cohort estimates should be used followed by random-effects meta-analysis. If all the variables in the final model are appropriate to be pooled, then the pooled analysis can be used instead of meta-analysis for that model type.

Lastly, results were visualized in forest plots and cohorts were classified by *de novo* diagnosis and disease duration less than or greater than the average disease duration. Non-European ancestry cohorts were annotated for cross-ancestry comparison.

### Software

Data cleaning was conducted using Python 3.12 (http://www.python.org/). All other analyses were conducted in R v.4.5.3 (http://www.r-project.org/) using metafor 5.0.1 for meta-analysis, survival 3.8.6 and broom (CPH), tidyverse for data manipulation, and base R glm (LR) and coxph (CPH) for per-cohort model fitting.

## RESULTS

### Cohort characteristics

In GP2 clinical data, 31 cohorts and 13,727 individuals had HY data suitable for modeling; 16 of these cohorts had longitudinal data (n = 6,936 individuals) [Table 1]. Disease duration also varied across cohorts as demonstrated in Table 1. Patients were predominantly male (n=9,311, 67.8%). Initial patient distributions were clustered at HY2 with few observed toward HY4 or more at baseline and relatively similar disease onset age across most cohorts. Figure S2 shows that a positive correlation exists between disease duration at baseline and Hoehn & Yahr stage.

### Outcome robustness

Figure S3 shows that the time-to-HY3 trajectories did not vary significantly (p = 0.170) between ON and OFF simulation using the PPMI clinical data. This supports the observation that HY3 stage3 is a relatively robust outcome, unrelated to ON/OFF status. In addition, in most clinical settings, participants tend to be in “ON” status at the clinic visit. This combined with Hawthorne’s effect leads to better performance in the clinic^8–11^. We concluded that the HY3 modeling without medication status could be acceptable for use in a GWAS context.

### Associations of Age, Sex, and Disease duration for HY

As shown in Figure 1, the base logistic model reported that age is robustly associated with HY3 (OR = 1.051, 95% CI[1.041-1.062]), while disease duration showed a significant association (OR = 1.140, 95% CI[1.114-1.166]). Male sex was also inversely associated with reaching HY3 (OR = 0.723, 95% CI[0.647-0.808]) for the logistic regression model.

**Figure 1.**
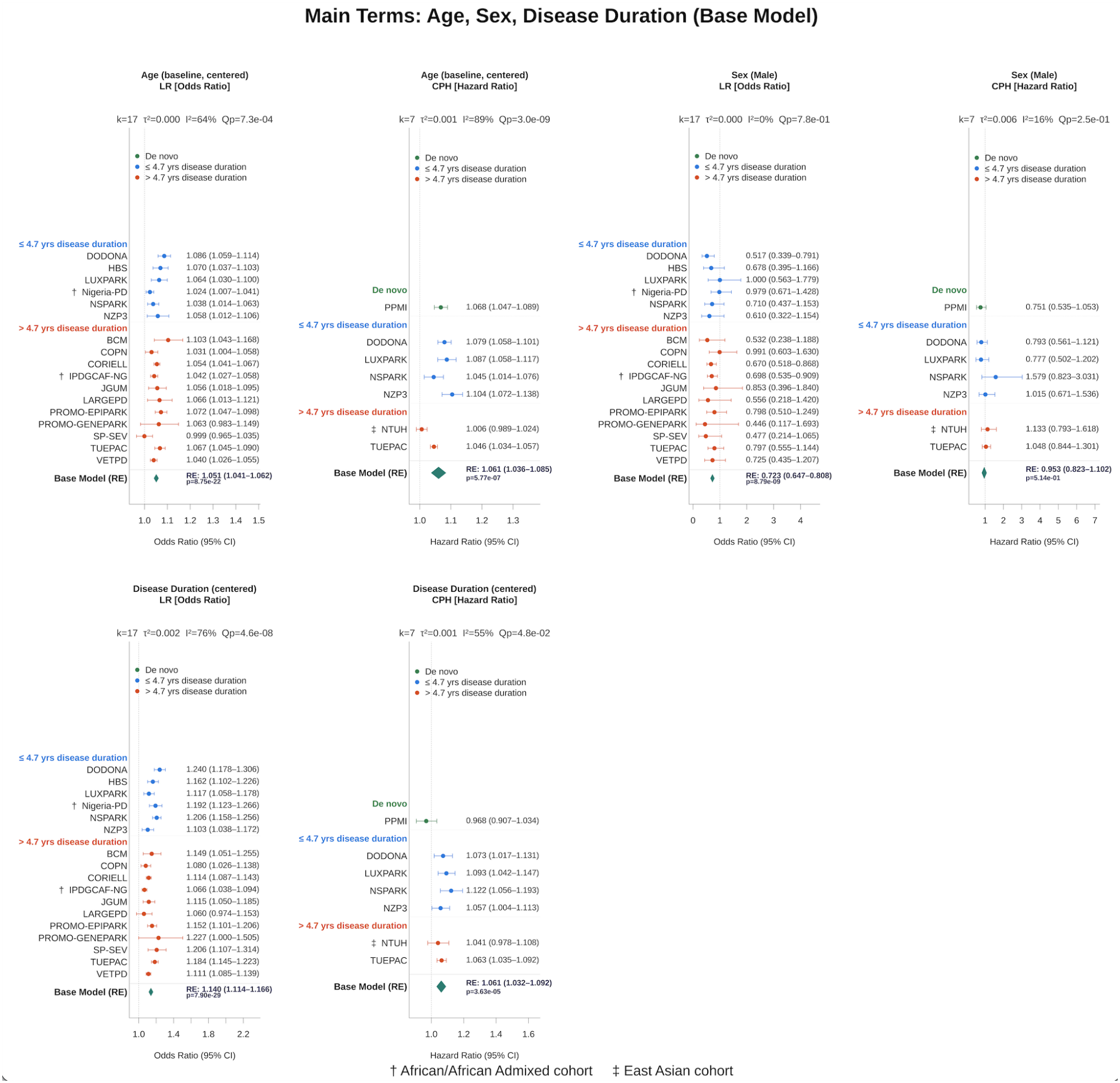
Forest plots showing odds ratios/hazard ratios for age, sex, and disease duration on HY3 across available cohorts. Dots indicate cohort-specific point estimates, horizontal lines represent 95% confidence intervals, and the diamond represents the random-effects (RE) meta-analysis estimate with its width corresponding to its 95% CI. τ^2^, I^2^, and Cochran’s p-value summarize heterogeneity. Logistic regression (LR) estimates are illustrated on the left with and Cox proportional hazards (CPH) estimates are illustrated on the right of each panel.

Like logistic regression, Cox proportional hazards results highlight that age (HR = 1.061, 95% CI[1.036-1.085]) and disease duration (HR = 1.061, 95% CI[1.032-1.092]) are significant. The magnitude of association for age was similar to the logistic model while that of disease duration was smaller. Also, there were observed cross-cohort differences for the age term (I^2^ = 89%). Sex (HR = 0.953, 95% CI[0.823-1.102]) did not reach significance (Figure 1).

### Ancestry and cohort classification

No clear differences between non-European ancestry and European cohorts were observed in either model, with the exception of the age term in Cox proportional hazards model. The East Asian cohort, NTUH, lies closest to HR = 1 compared to the other European cohorts (Figure 1) though this might not clearly reflect a pattern of ancestry-based differences with one cohort for comparison (n=351 EAS versus n=12,769 EUR). There were no clear trends between cohorts classified as *de novo*, disease duration less than 4.7 years, and disease duration greater than 4.7 years in either model (Figure 1, Figure S4-S9).

### Final Model Formulas

While building the logistic regression model, estimates for age squared (OR = 1.001, 95% CI[1.000-1.001]) and disease duration-squared (OR = 0.994, 95% CI[0.991-0.997]) were both significant, demonstrating the non-linear associations of both terms on the outcome (Table 2) while the cubic terms were unnecessary (Figure S5, Figure S7). The age and sex interaction term had a non-significant meta-analyzed interaction with some observed cohort variation. Similarly, the sex and disease duration interaction terms showed non-significant pooled interaction with some inconsistency across studies, some individual cohorts showing significant effects in opposite directions (Figure S8, Figure S9, Table 2).

Results of the joint multivariate meta-analysis indicate that the final model formula for logistic regression should be HY3 ∼ age + sex + disease duration + age-squared + disease duration-squared. Screening for pooling eligibility revealed that cohorts may be combined per the two-step gated decision tree – the pooled point estimate lying within the 95% CI of the meta random-effects estimate for each term, maintaining the same effect direction, and not showing high heterogeneity across each term in the final model (Table 2).

Conversely, in Cox proportional hazards, the higher-order terms for age and disease duration were not significant (Figure S4-S7). Consistent with the other model type, the sex-modifying interaction terms for age and disease duration were excluded from the model, as they showed no significant association with time-to-HY3 (Figure S8, Figure S9, Table 2).

These results indicate that the final model formula for time-to-HY3 should be the base model: HY3 ∼ age + sex + disease duration. Though the pooled point estimate for age was in agreement with the meta random-effects, high heterogeneity was observed (I^2^=89%), revealing that cohorts may not be combined (Table 2).

## DISCUSSION

The aims of this study were two-fold: (1) to validate HY3 as a clinical outcome for motor progression and assess the impact of medication on HY3, and (2) establish a framework for progression modeling by key variables that may be associated with HY3 and how they may vary across cross-sectional and longitudinal model approaches on a large, multi-cohort multi-ancestry dataset. Using the latest GP2 release 12 dataset, we used a sequential multivariate meta-analysis approach to build the robustly associated variables for both a logistic regression and Cox proportional hazards model. Importantly, we mapped where cross-cohort pooling is a valid approach. The goal of this framework was to provide a generalizable guide for modeling strategies for future progression GWAS on large-scale, global datasets.

The two stage modeling approach using a logistic model for baseline HY3 and a survival model for time-to-HY3 provide distinct insights. The baseline logistic model analyzed all participants at baseline including those who were relatively older, with longer disease duration, and with advanced HY stage, while the survival model only included those with milder symptoms: HY stage of 1 or 2 at baseline. The difference in the analyzed populations might explain the different magnitudes of associations in sex and disease duration in the base analyses of these two models (Figure 1), as well as the additional non-linearity of associations with age and disease duration consistently observed in the logistic model. Although significant, the non-linear components were much smaller than the magnitude of the linear associations so that the survival model without the non-linear components of age and disease duration would be similar in its model quality even if these variables have had truly non-linear associations. In genetic analyses, searching for variants associated with the progression would benefit from the two-stage approach. For example, if a variant is only associated with the earlier phase of the progression but not the later phase, it could only be detected in the baseline analysis. Together, the baseline analysis and the survival analysis provide a more complete picture of how a variant can be associated with the progression.

Another aspect of time-to-event modeling is shifting the time origin of the survival clock to the disease onset instead of enrollment. The variation of this delayed enrollment model is to generate the time=0 (onset) observation, and to analyze everyone in the data including those with HY stage 3 or more at the baseline. However, these methods require specific consideration of the period between the onset and the baseline. We pre-specified the enrollment-origin model because it yields an estimate defined by the study inclusion criteria and requires no assumptions about the unobserved pre-enrollment period.

A second specification for survival modeling concerns baseline severity. Baseline severity is often a strong predictor of progression, and adjustment for prognostic baseline covariates is recommended for efficiency when estimating drug efficacy in trials^12^; consistent with this, baseline HY at entry (1 vs 2) was associated with the hazard of reaching HY≥3 in our data (Figure S10). For a model intended for use in a a GWAS of disease progression, however, we deliberately excluded it: baseline severity already reflects prior progression, so it lies on the causal path from a genetic variant to the outcome, and adjusting for it would block part of that path and remove the very genetic effect the GWAS seeks to detect.

Interestingly, the heterogeneity in the baseline logistic model was moderate across the GP2 cohorts even though the study was conducted in different settings and in different ancestral backgrounds. Based on that, we recommend to conduct a single GWAS for the baseline logistic analysis with the pooled data. Conversely, the heterogeneity in age in the survival model rejected the pooling option. The observed between-cohort variability of the survival model could be coming from the variation of the longitudinal observations such as follow-up interval, disease duration and data completeness.

Our results align with previous studies.^13,17–19^ Age has been well documented as a significant PD progression predictor, with increased age at PD diagnosis showing faster rates of motor progression^13,14^. Men with Parkinson’s disease have been reported to progress faster in both motor and cognitive symptoms with the exception of dyskinesia^20^. Interestingly, the logistic model showed the opposite than expected association -male sex being associated with the inverse OR of HY3. It is possible that this may be due to the fact that the retropulsion test to define HY stage 3 may be examiner-dependent. The insignificant association in the survival model might have reflected the complex relationship of sex and the progression, further highlighting the difference between prevalence and survival analysis.

The following study limitations warrant discussion. First, the cohorts differ in study design, follow-up duration and visit intervals, and how HY was assessed. This may contribute to heterogeneity in the survival model. Next, we only adjusted for age, sex and disease duration. Other variables such as medication status and/or the presence of advanced therapies such as deep brain stimulation (DBS), motor fluctuations and/or dyskinesias that may affect the severity of motor symptoms, were not taken into consideration in the model. Furthermore, we used most available variables in the cohorts to model disease progression. We additionally assessed the impact of the ON versus OFF state, only for time-to-HY3. Second, ancestral diversity was limited in both model types, thus making it difficult to make cross-ancestry comparisons. As more diverse cohorts are included in GP2, cross-ancestry comparisons will become more informative. Third, HY is only observed at the clinic visit and an event could have occurred before the visit. However, the interval censoring model is computationally expensive and not possible at a GWAS scale. Detecting signals with ordinary survival analysis and then confirming it with an interval censoring model for sensitivity analysis could be a more realistic workflow.

The main strength of this study is that we used the largest Parkinson’s disease cohort data for HY available to date. In addition, we validated the endpoint itself before modeling, and pre-specified an explicit rule for deciding between pooled and cohort-level analysis. To conclude, we provided a pre-GWAS base model framework for HY3 progression in PD, transferable to future GP2 releases and to other multi-site, muli-ancestry consortia efforts. In GP2 Release 12, the cross-sectional model met our criteria for pooling whereas the longitudinal model did not; this indicates that baseline and progression analyses should not be assumed to share the same analytical strategy. This framework could potentially allow for robust genetic progression GWAS on multi-site and multi-ancestry data. Lastly, understanding the relationship between HY3 and progression predictors in a large-scale dataset could provide insight into patient stratification for clinical trial participation and design.

## Data Availability

Data (DOI 10.5281/zenodo.20932193, release 12) used in the preparation of this article were obtained from the Global Parkinson's Genetics Program (GP2; https://gp2.org). Specifically, we used Tier 2 data from GP2 release 12. GP2 is a research program of Aligning Science Across Parkinson's (ASAP) (https://ror.org/03zj4c476), managed by the Coalition for Aligning Science (CAS) (https://ror.org/00rf4ez40). The Michael J. Fox Foundation for Parkinson's Research (MJFF) (https://ror.org/03arq3225) is the funding and strategic partner. For a complete list of GP2 members see https://doi.org/10.5281/zenodo.7904831. Data used in the preparation of this article was also obtained on [2026-04-01] from the Parkinson's Progression Markers Initiative (PPMI) database (www.ppmi-info.org/access-dataspecimens/download-data), RRID:SCR_006431. For up-to-date information on the study, visit www.ppmi-info.org.
All code generated for this article, and the identifiers for all software programs and packages used, are available on GitHub [https://github.com/GP2code/GP2-PD-ProgressionHY-GWAS] and were given a persistent identifier via Zenodo [DOI: 10.5281/zenodo.24204282].

https://zenodo.org/records/20932193

## ACKNOWLEDGMENTS

This project was supported as part of the Global Parkinson’s Genetics Program (GP2) (https://gp2.org), a research program of Aligning Science Across Parkinson’s (ASAP) (https://ror.org/03zj4c476). ASAP is managed by the Coalition for Aligning Science (CAS) (https://ror.org/00rf4ez40). The Michael J. Fox Foundation for Parkinson’s Research (MJFF) (https://ror.org/03arq3225) is the funding and strategic partner. For a complete list of GP2 members see https://doi.org/10.5281/zenodo.7904831.

Data used in the preparation of this article were obtained from the Accelerating Medicine Partnership® (AMP®) Parkinson’s Disease (AMP PD) and Parkinson’s Disease & Related Disorders (AMP PDRD) Knowledge Platform. For up-to-date information on the study, visit https://www.amp-pdrd.org.

The AMP® PD program is a public-private partnership managed by the Foundation for the National Institutes of Health and funded by the National Institute of Neurological Disorders and Stroke (NINDS) in partnership with the Food and Drug Administration (FDA), National Institute on Aging (NIA), Aligning Science Across Parkinson’s (ASAP) initiative; Celgene Corporation, a subsidiary of Bristol-Myers Squibb Company; GlaxoSmithKline plc (GSK); The Michael J. Fox Foundation for Parkinson’s Research (MJFF); AbbVie Inc.; Pfizer Inc.; Sanofi US Services Inc.; and Verily Life Sciences LLC. The AMP® PDRD program is a public-private partnership managed by the Foundation for the National Institutes of Health and funded by the National Institute of Neurological Disorders and Stroke (NINDS) in partnership with the Food and Drug Administration (FDA), National Institute on Aging (NIA), AbbVie Inc.; Aligning Science Across Parkinson’s (ASAP) initiative; C2N Diagnostics, LLC; CurePSP; GlaxoSmithKline plc (GSK); Denali Therapeutics Inc.; Laboratory Corporation of America Holdings (Labcorp); The Michael J. Fox Foundation for Parkinson’s Research (MJFF); Sanofi US Services Inc.; and Verily Life Sciences LLC.

ACCELERATING MEDICINES PARTNERSHIP and AMP are registered service marks of the U.S. Department of Health and Human Services.

Clinical data used in preparation of this article were obtained from the (i) Harvard Biomarkers Study (HBS), (ii) MJFF Parkinson’s Progression Markers Initiative (PPMI), and (iii) the NINDS Study of Urate Elevation in Parkinson’s Disease, Phase 3 (SURE-PD3).

The Harvard Biomarker Study (HBS) is a collaboration of HBS investigators [full list of HBS investigators found at https://www.bwhparkinsoncenter.org/biobank] and funded through philanthropy and NIH and Non-NIH funding sources. The Stephen & Denise Adams Center for Parkinson’s Disease Research of Yale School of Medicine is funded through philanthropy and NIH and non-NIH funding sources. The HBS and CPDR-Y Investigators have not participated in reviewing the data analysis or content of the manuscript.

PPMI – a public-private partnership – is funded by the Michael J. Fox Foundation for Parkinson’s Research and funding partners, including AbbVie, Alamar Biosciences, Aligning Science Across Parkinson’s (ASAP), Arrowhead Pharma, Arvinas, AskBio, BIAL, BioArctic, Biohaven, BlueRock Therapeutics, Bristol Myers Squibb, Calico Labs, Capsida Biotherapeutics, Critical Path Institute, DaCapo Brainscience, Denali, Edmond J. Safra Foundation, Eli Lilly, Gain Therapeutics, GE Healthcare, Genentech, GSK, Insitro, Johnson & Johnson Innovative Medicine, Lundbeck, Merck, Neumora, Neuron23, Novartis, Olink, Regeneron, Roche, Sanofi, Tenvie, UCB, Vanqua Bio, Voyager Therapeutics, The Weston Family Foundation.

The Study of Urate Elevation in Parkinson’s Disease, Phase 3 (SURE-PD3) is funded by the National Institute of Neurological Disorders and Stroke (NINDS) at the National Institutes of Health with support from The Michael J. Fox Foundation and the Parkinson Study Group. For additional study information, visit https://clinicaltrials.gov/ct2/show/NCT02642393. The SURE-PD3 investigators have not participated in reviewing the data analysis or content of the manuscript.

## DATA & CODE AVAILABILITY

Data (DOI 10.5281/zenodo.20932193, release 12) used in the preparation of this article were obtained from the Global Parkinson’s Genetics Program (GP2; https://gp2.org). Specifically, we used Tier 2 data from GP2 release 12. GP2 is a research program of Aligning Science Across Parkinson’s (ASAP) (https://ror.org/03zj4c476), managed by the Coalition for Aligning Science (CAS) (https://ror.org/00rf4ez40). The Michael J. Fox Foundation for Parkinson’s Research (MJFF) (https://ror.org/03arq3225) is the funding and strategic partner. For a complete list of GP2 members see https://doi.org/10.5281/zenodo.7904831. Data used in the preparation of this article was also obtained on [2026-04-01] from the Parkinson’s Progression Markers Initiative (PPMI) database (www.ppmi-info.org/access-dataspecimens/download-data), RRID:SCR_006431. For up-to-date information on the study, visit www.ppmi-info.org.

All code generated for this article, and the identifiers for all software programs and packages used, are available on GitHub [https://github.com/GP2code/GP2-PD-ProgressionHY-GWAS] and were given a persistent identifier via Zenodo [DOI: 10.5281/zenodo.24204282].

## CONFLICTS OF INTEREST

IM receives an honorarium from the Parkinson’s Foundation for serving on the PDGENEration steering committee. NO receives honoraria and support for meeting attendance/travel from the International Parkinson and Movement Disorder Society, and support for meeting attendance/travel from the Michael J Fox Foundation for Parkinson’s Research. CK has served as a medical advisor to Centogene and Biogen and received speakers’ honoraria from Bial and royalties from Oxford University Press and Springer Nature. NB has received honoraria from AbbVie, Bial, Ipsen, Merz, Teva, and Zambon. NB has also received research grants from the German Research Foundation (DFG; FOR2488), the Michael J. Fox Foundation, the EU Joint Programme – Neurodegenerative Disease Research (JPND), BFMTR, the Parkinson Stiftung, and the Else Kröner-Fresenius-Stiftung (EKFS). CB declares support from ASAP. All other authors declare no competing interests.

## Notes

### Author Declarations

Data (DOI 10.5281/zenodo.20932193, release 12) used in the preparation of this article were obtained from the Global Parkinson's Genetics Program (GP2; https://gp2.org). Contributing sites underwent independent patient consent and ethics approvals prior to sharing data with GP2, thus no no additional institutional ethics approval was needed.

