## Supplemental Figures for "A Multi-Cohort Modeling Framework for Parkinson’s Disease Motor Progression Using Hoehn & Yahr Staging"

### Slide 1
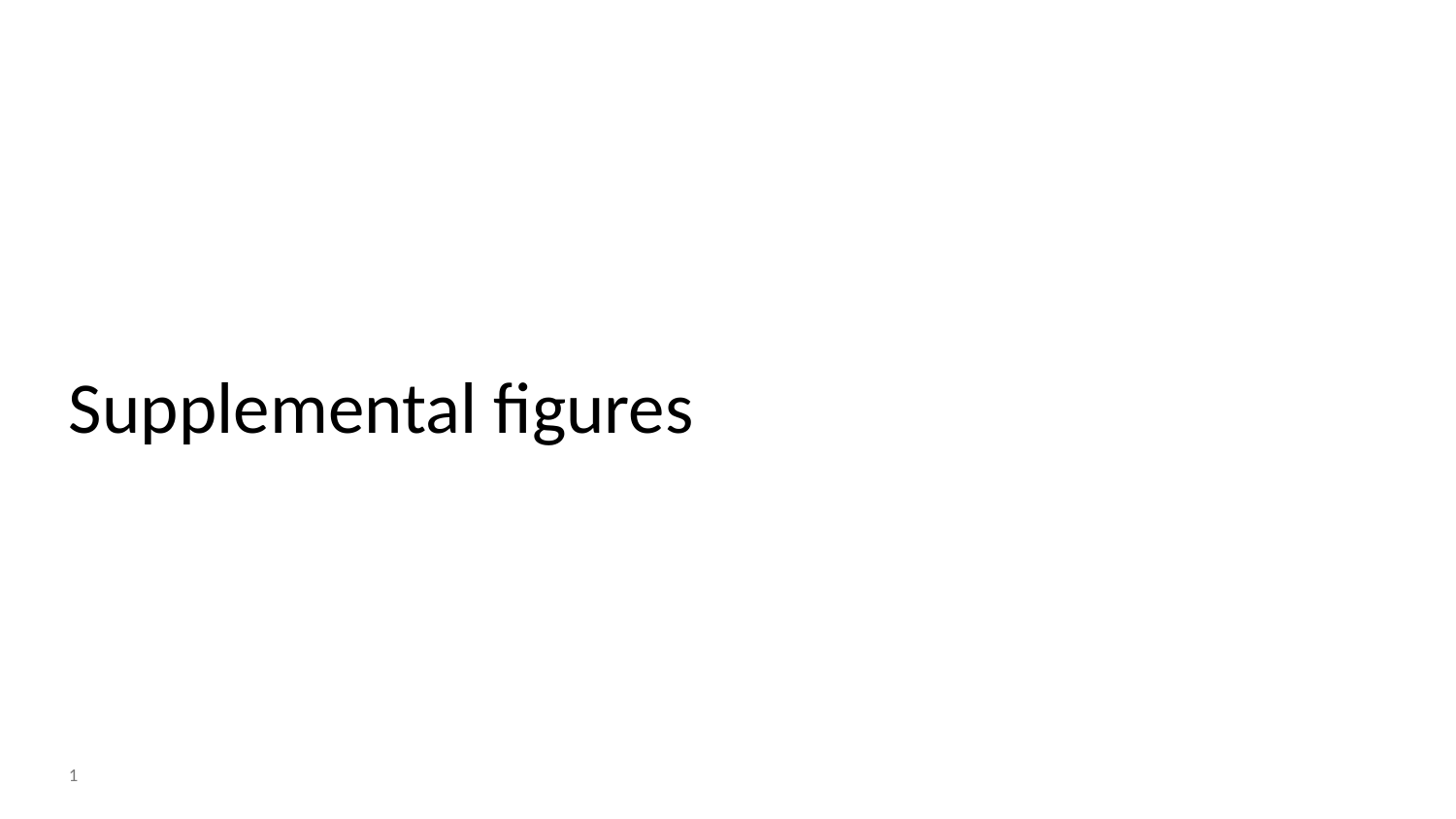

#### Supplemental figures
1

### Slide 2
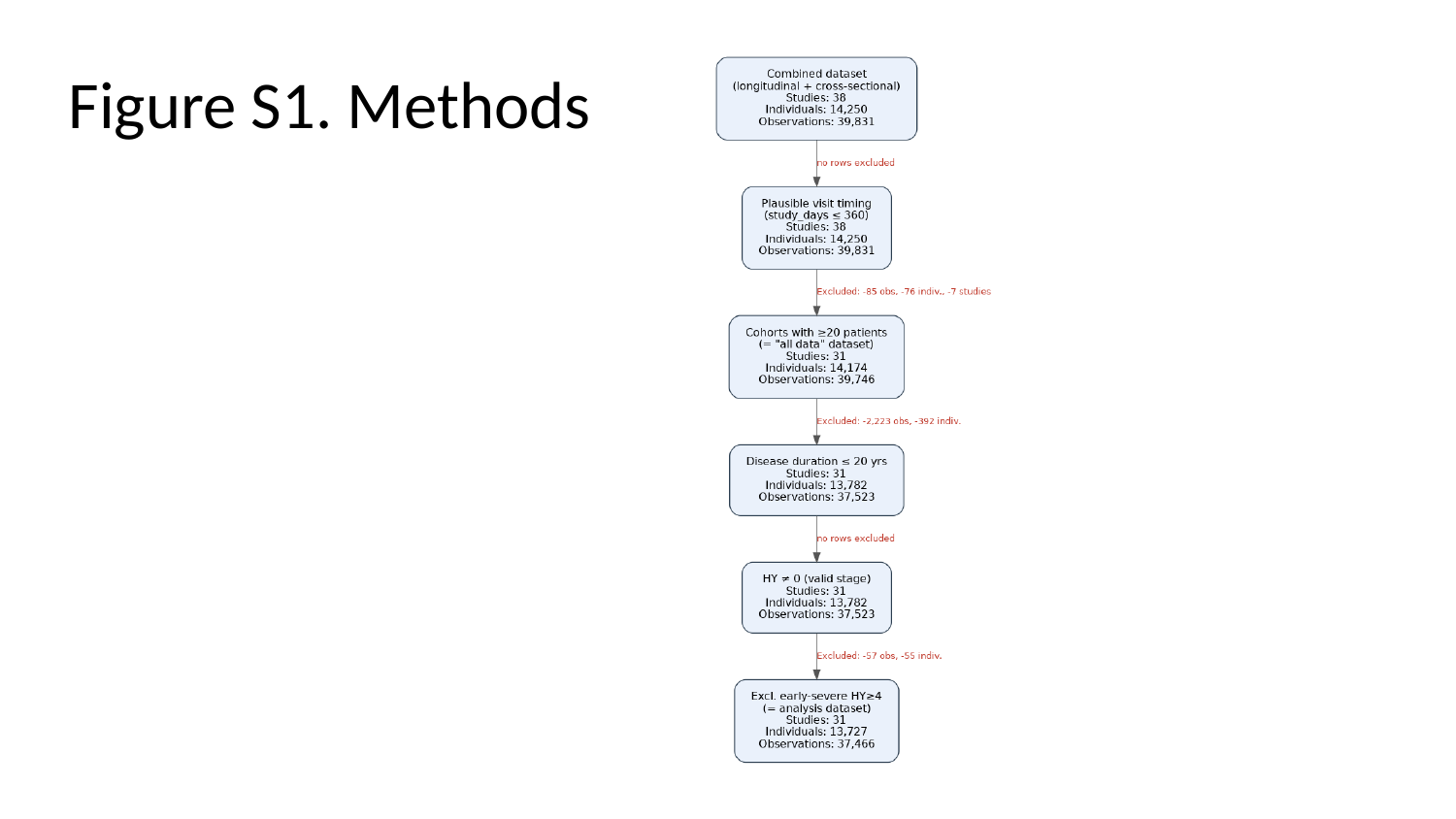

#### Figure S1. Methods

### Slide 3
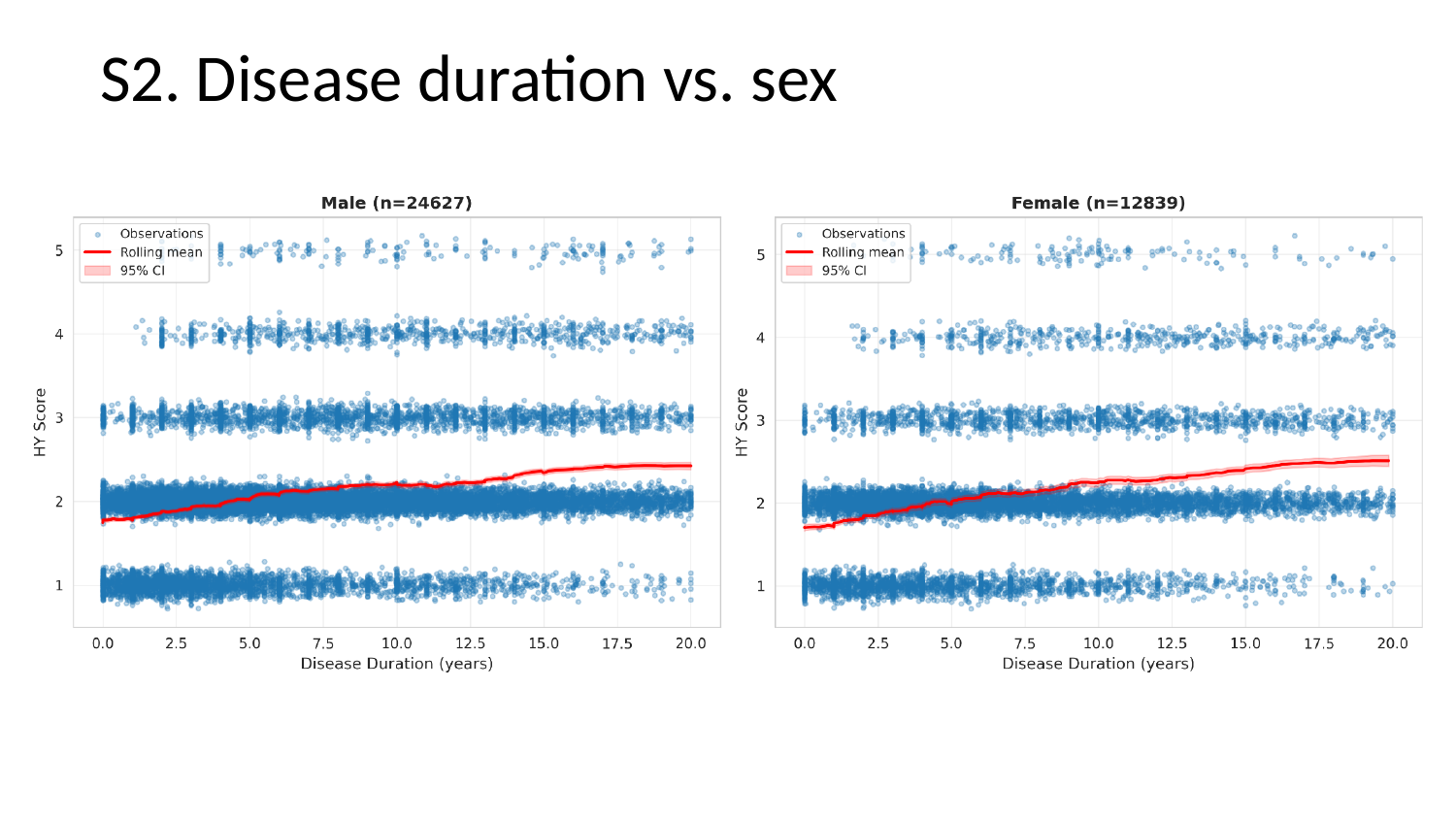

#### S2. Disease duration vs. sex

### Slide 4
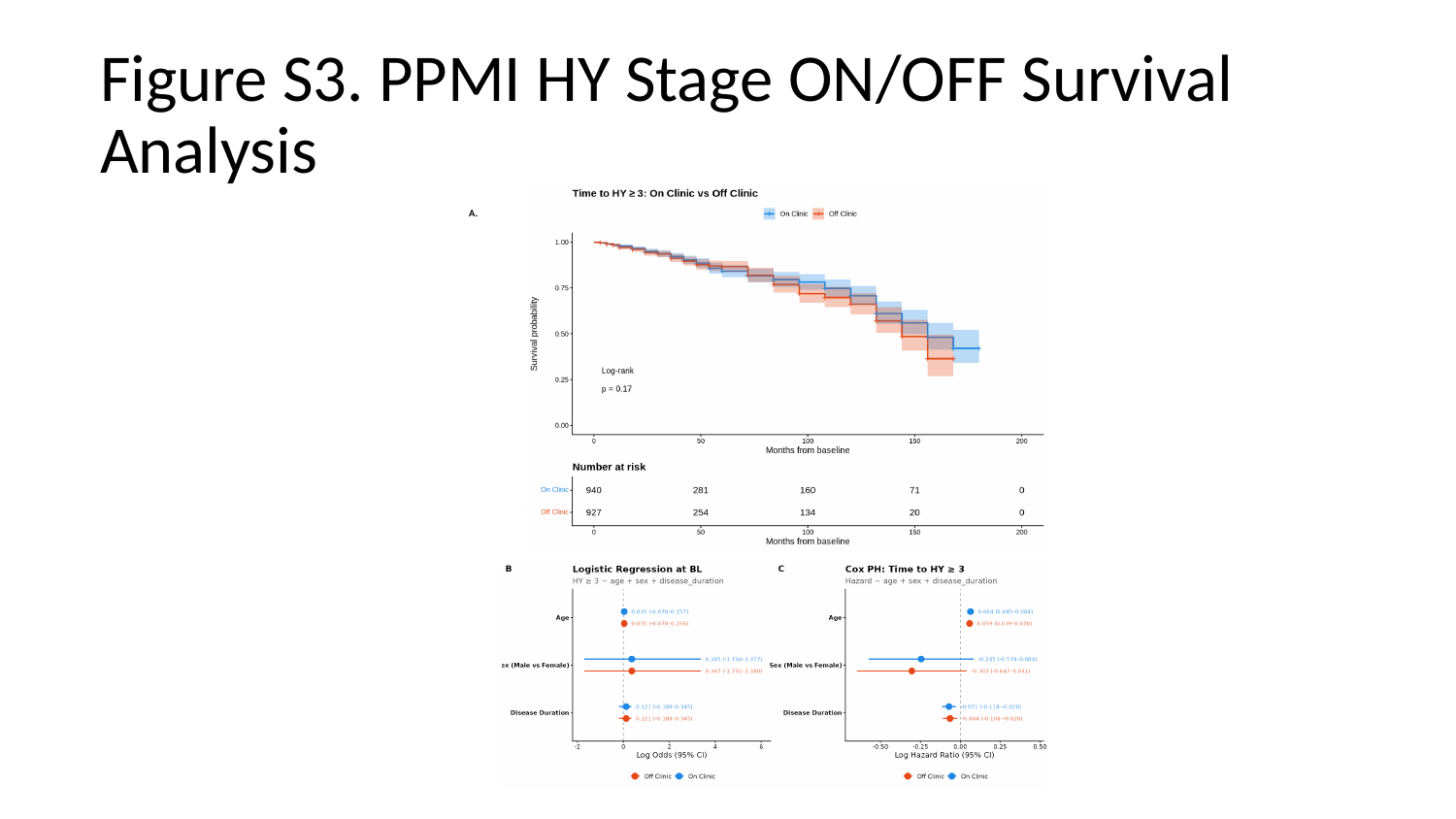

#### Figure S3. PPMI HY Stage ON/OFF Survival Analysis
A.

### Slide 5
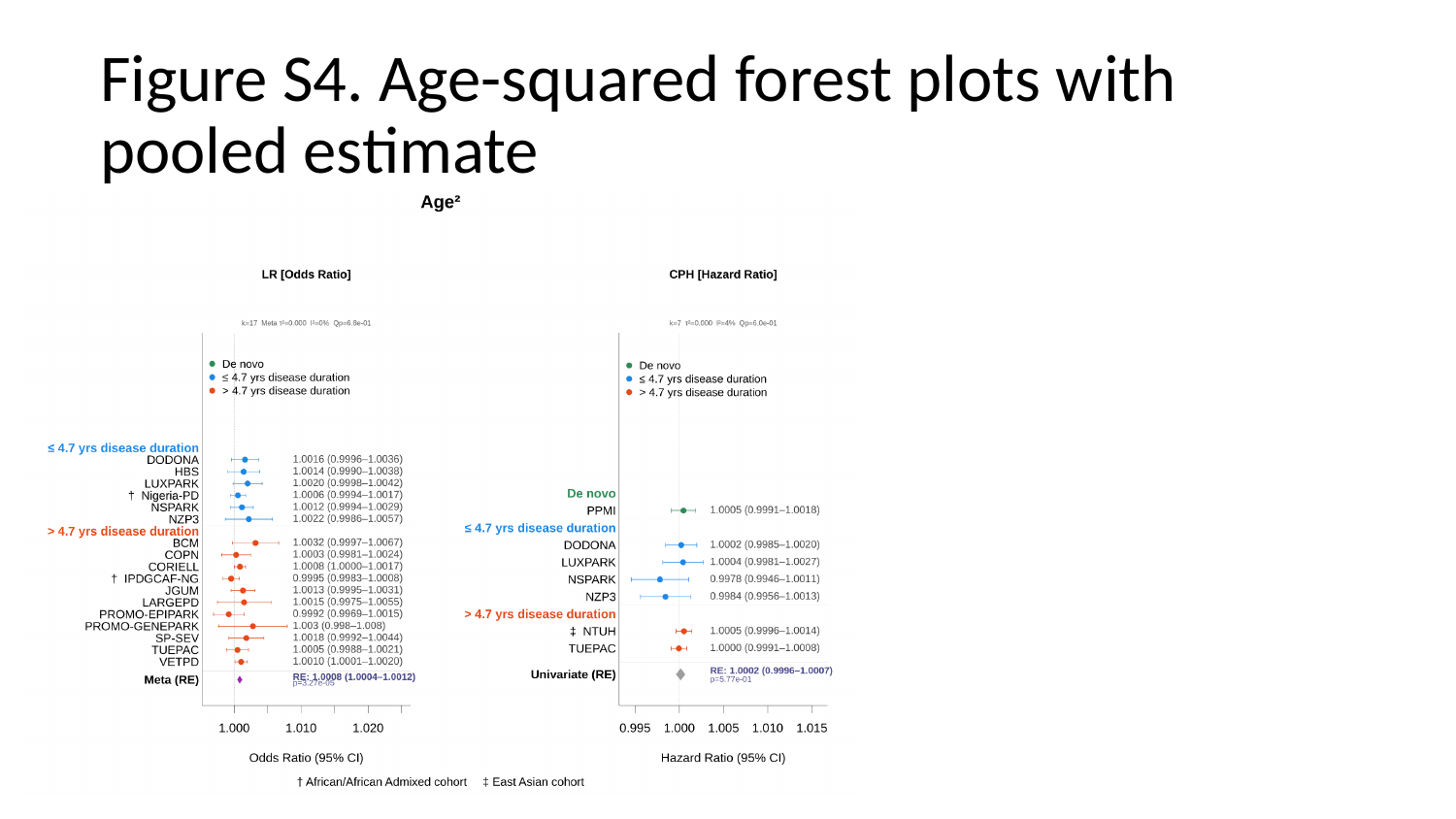

#### Figure S4. Age-squared forest plots with pooled estimate

### Slide 6
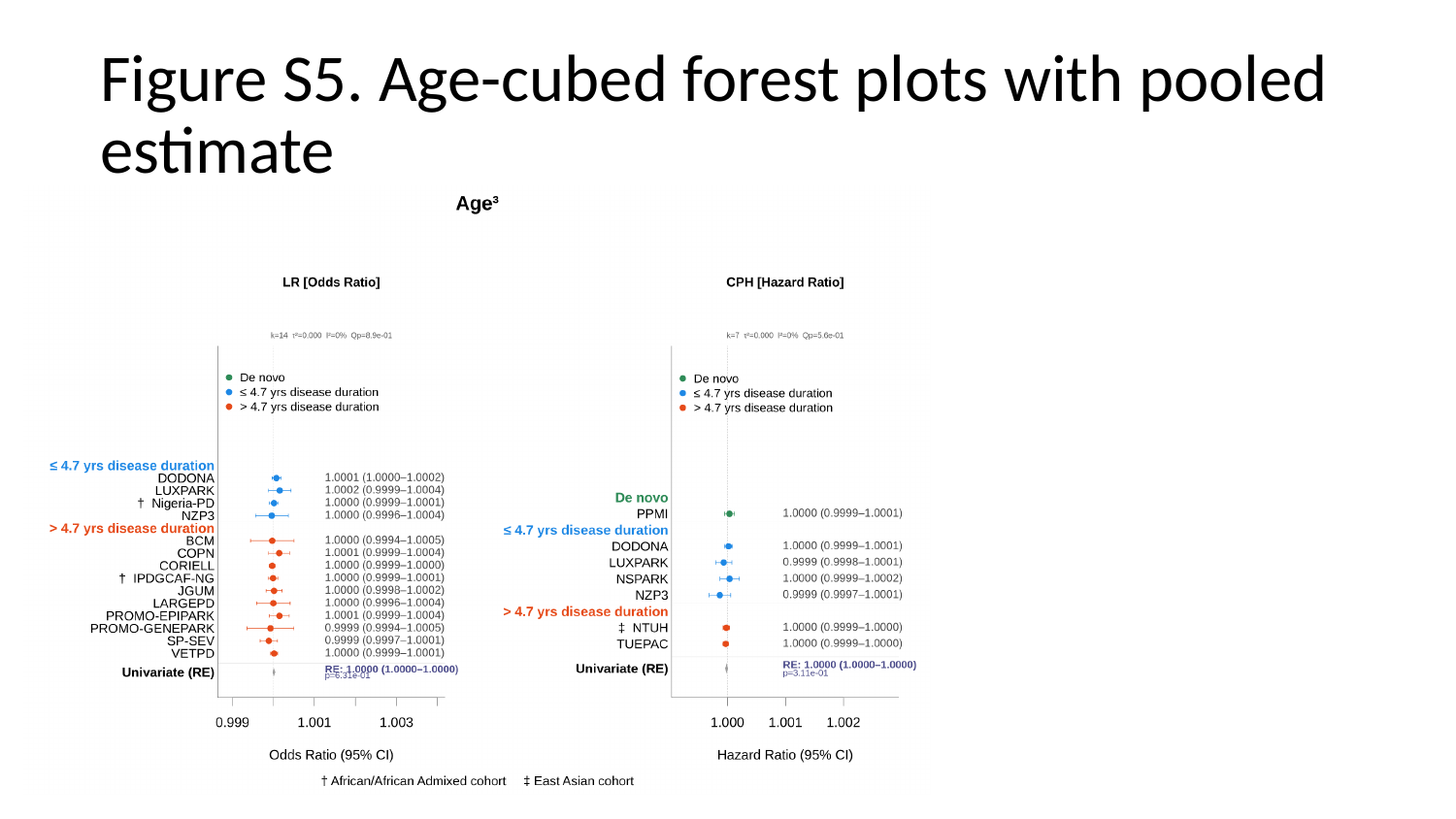

#### Figure S5. Age-cubed forest plots with pooled estimate

### Slide 7
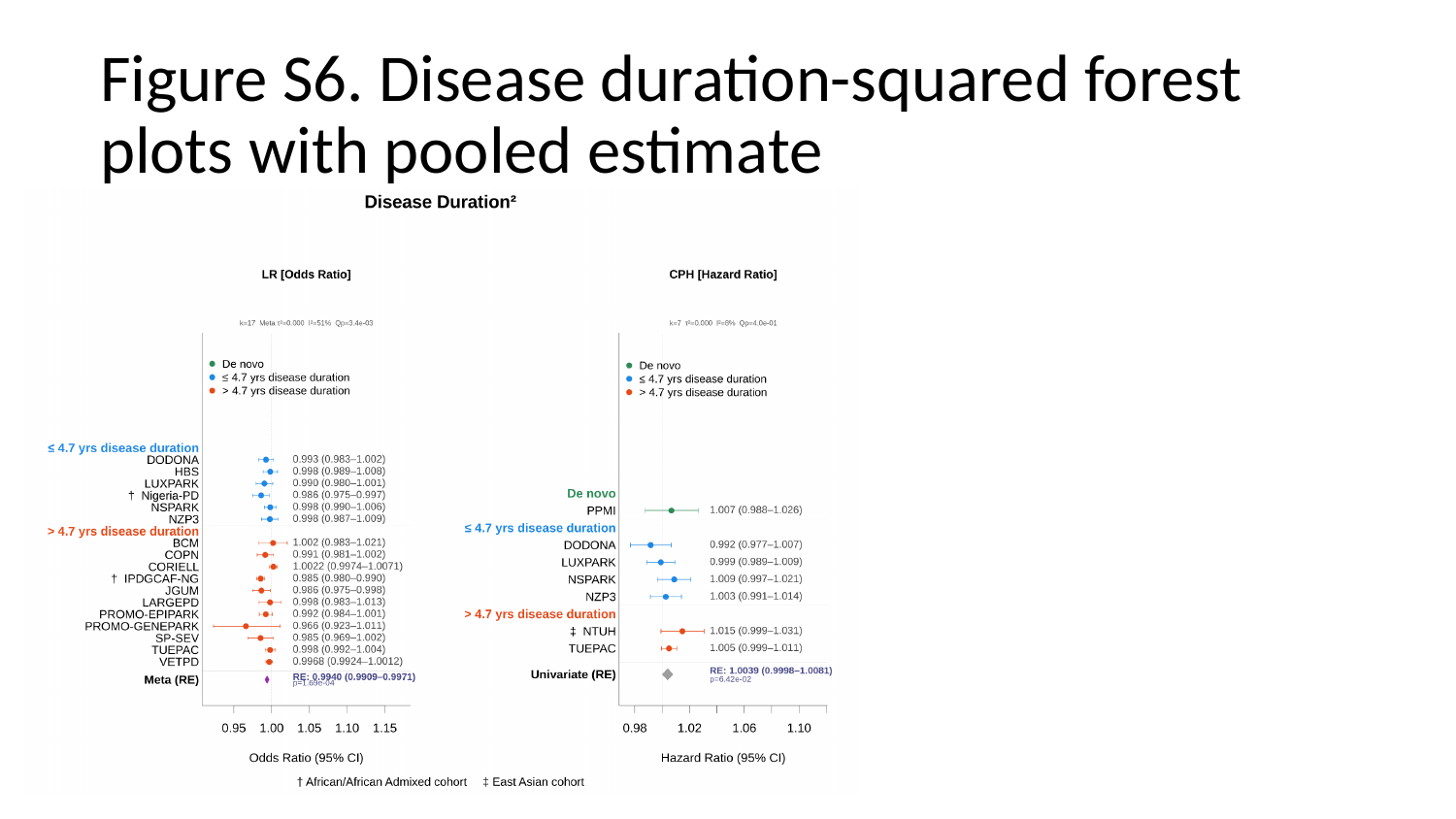

#### Figure S6. Disease duration-squared forest plots with pooled estimate

### Slide 8
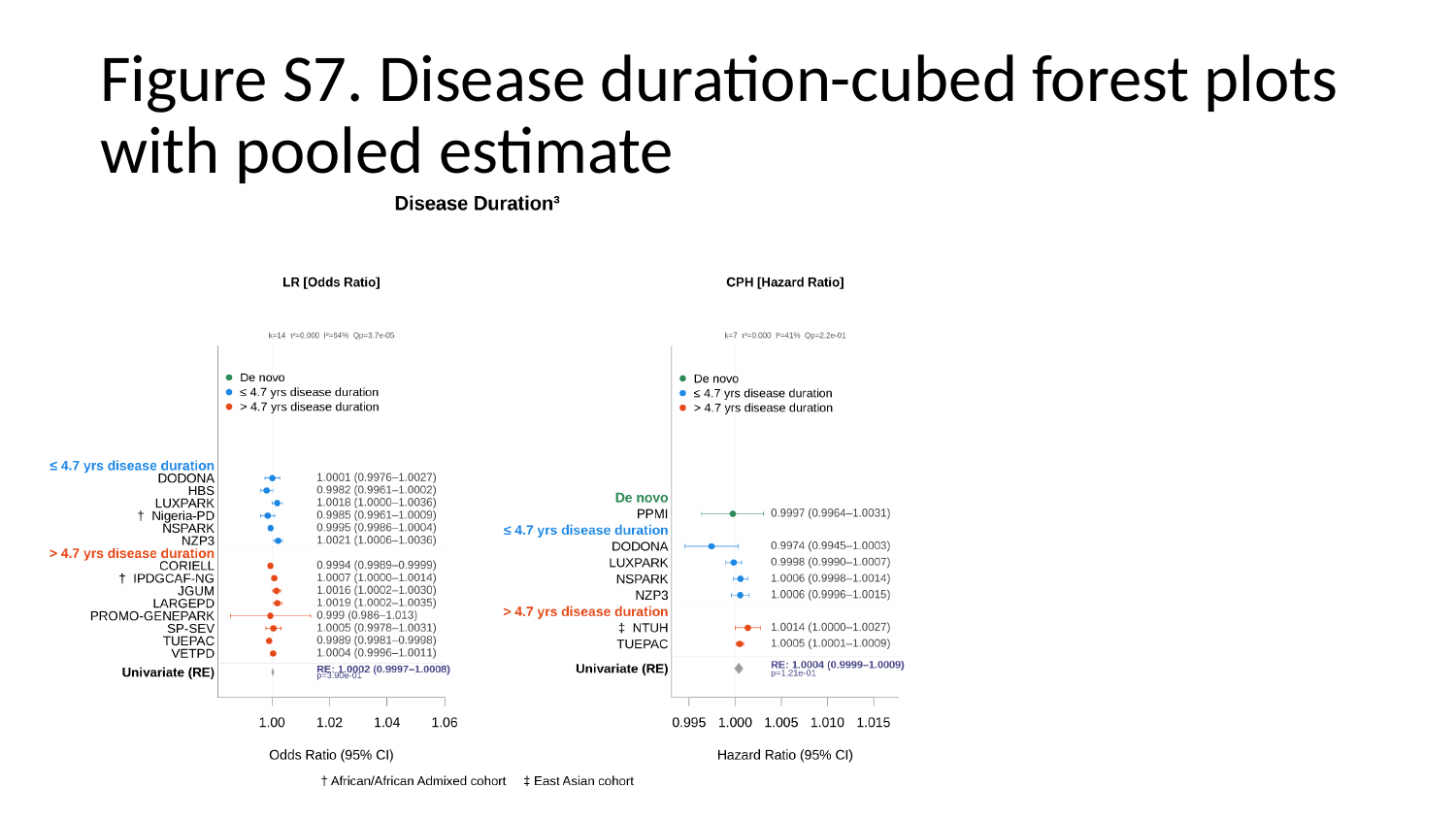

#### Figure S7. Disease duration-cubed forest plots with pooled estimate

### Slide 9
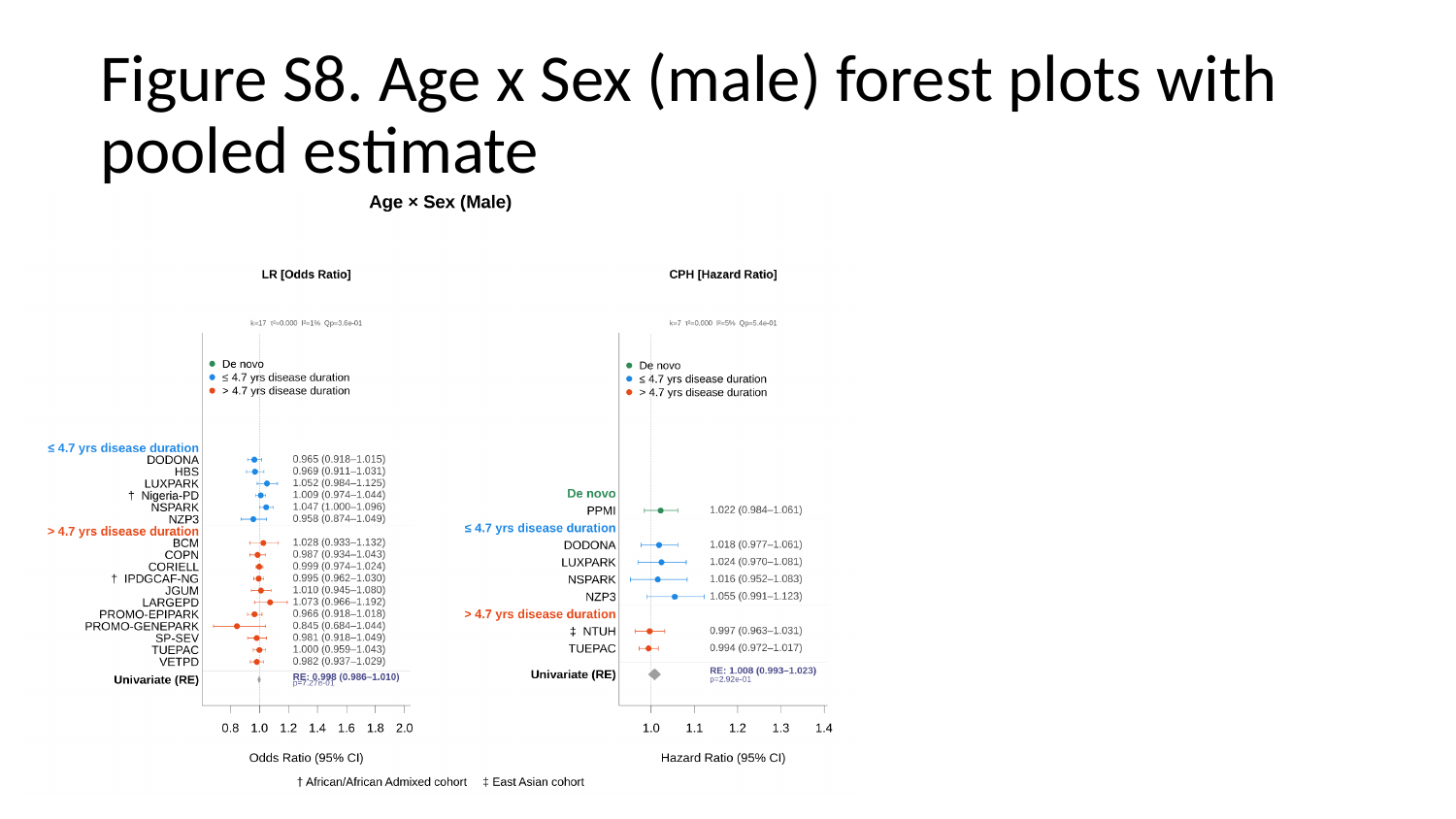

#### Figure S8. Age x Sex (male) forest plots with pooled estimate

### Slide 10
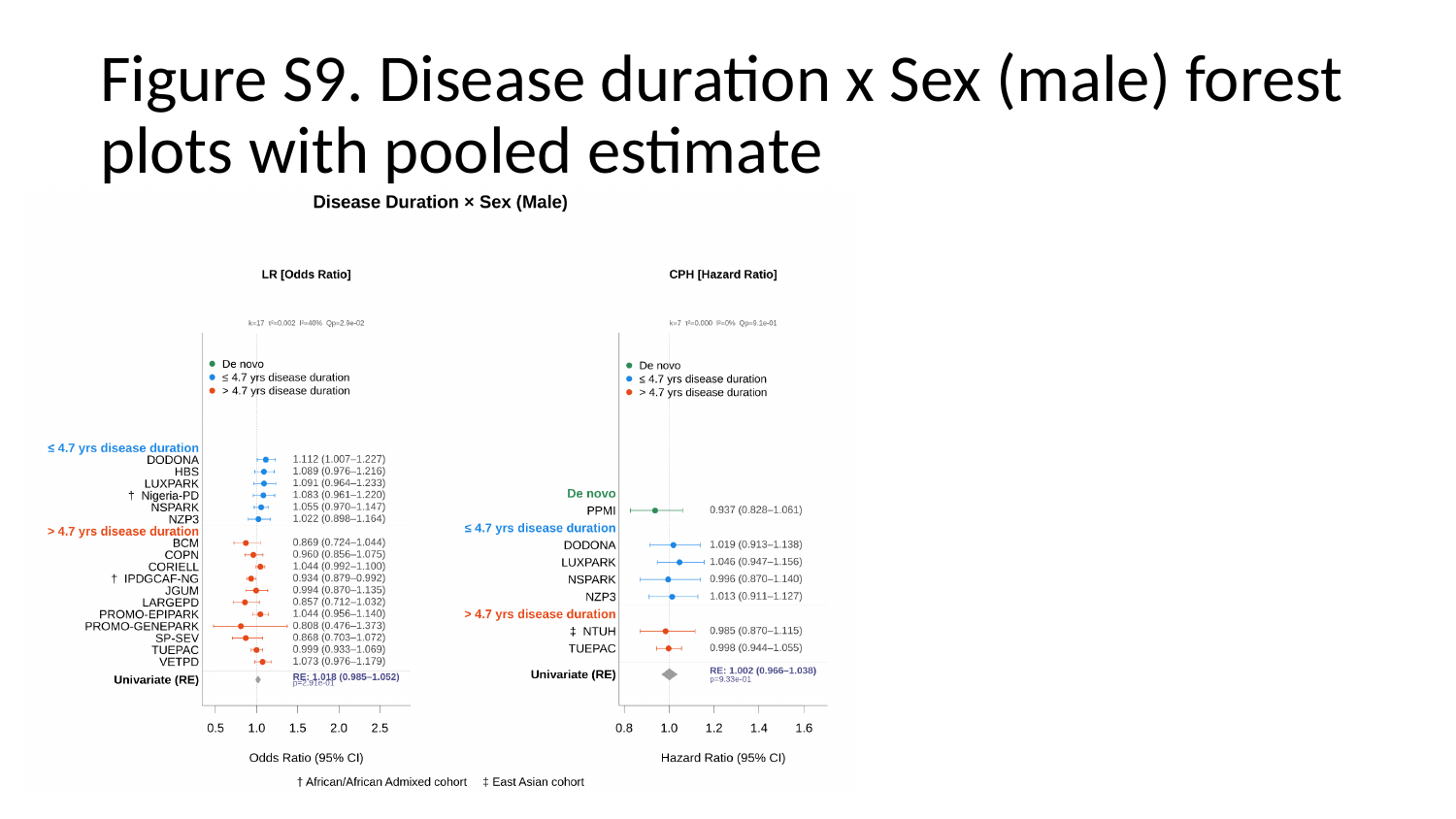

#### Figure S9. Disease duration x Sex (male) forest plots with pooled estimate
